# Clinicians Vibe Coding Their Own Tools to Monitor Patients with Type 1 Diabetes

**DOI:** 10.64898/2026.12.06.26369507

**Authors:** Elizabeth Healey, Sadie Lee, Marisa Ashour, Matthew H. Garber, Lucas Sikina, Daniel Gottlieb, Kenneth D. Mandl

**Author notes:** Corresponding author: Dr. Kenneth D. Mandl, Computational Health Informatics Program, Boston Children’s Hospital, Landmark 5506, Mail Stop BCH3187, 401 Park Drive, Boston, MA 02215, USA.

## Abstract

**Background:** Artificial intelligence (AI) coding agents enable individuals without programming knowledge to generate working software (“vibe coding”). We sought to measure whether clinicians who care for patients with type 1 diabetes can use vibe coding to build new functions for monitoring a patient panel, their perceptions of the utility, and their concerns related to these tools.

**Methods:** Each clinician had one vibe coding session of up to 30 minutes. Participants began with a template showing electronic health record (EHR) data, retrieved through a Fast Healthcare Interoperability Resources (FHIR) API, alongside continuous glucose monitoring (CGM) data for 200 synthetic patients. Participants completed pre- and post-session surveys and a post-session interview. We characterized the features built during sessions and evaluated the software produced in each session. Themes were identified from participant responses using inductive analysis.

**Results:** Eight clinicians participated, including five pediatric endocrinologists and three diabetes nurse educators. Four clinicians reported no prior programming experience. Each participant built at least six new features (mean, 9.9). The most common new features were panel columns (38 features in eight sessions), individual patient component edits (10 features in four sessions), and new filtering options (9 features in four sessions). Common data types used were clinical CGM metrics (six participants), past diabetes visits (five participants), and sensor wear time (five participants). Common subthemes expressed in the post-session survey responses and interviews included trust in agent explanations (five participants), recognizing difficulty in ensuring accuracy (six participants), and positive views on customization (five participants). All applications passed the security checks; three applications had unhandled edge cases, mostly in timestamp handling, and one had a data-handling issue.

**Conclusion:** Clinicians, some without programming experience, used a coding agent to build custom panel management tools combining EHR and CGM data. With engineering review and validation on real data, this approach could give clinicians views of patient data that fit their practice, instead of one design for all users.

## Introduction

Patient data inform many of the decisions clinicians make, and much of those data are accessed through electronic health records (EHRs). Yet EHRs provide largely standardized interfaces, while the questions clinicians ask, the data they prioritize, and the ways they use those data vary across clinical contexts and individual practitioners. Clinicians need the flexibility to organize, combine, and analyze data in ways that fit their clinical questions and workflows. This need extends beyond the EHR itself, as important sources such as wearable devices and genomic testing often remain separate.

Advances in artificial intelligence (AI) coding agents enable people with limited programming knowledge to generate working software through plain-language instructions.^1^ Applied to medicine, this approach, called vibe coding,^2,3^ could let clinicians build applications around their own practice needs.

Custom applications are particularly valuable when patient data are distributed across multimodal sources. Type 1 diabetes (T1D) illustrates this challenge: EHRs typically do not integrate data from patient-owned devices, such as continuous glucose monitors (CGM). Patients with T1D generate continuous streams of glucose data, often shared with clinicians in real time.^4^ Yet clinicians often lack the tools to organize, analyze, and act on these data, whether monitoring patients remotely or during clinic visits.^5^ We asked clinicians to use a coding agent to customize a panel management application for youth with T1D, for example by adding data visualizations, statistics, and alerts, using synthetic data. We report what clinicians built, what code review found, and how clinicians judged the experience.

## Methods

### Study Procedure

The Boston Children’s Hospital Institutional Review Board approved the study; completing the surveys indicated consent. We recruited clinicians from the hospital’s Division of Endocrinology by email and peer referral. Participants first completed a survey on their practice, unmet needs, programming experience, and views on generative AI. Sessions were held over Zoom between October 7 and 28, 2026. The coding agent was the Claude Code desktop application.^6^ Every session started from the same prompt and the same instruction file for the agent (CLAUDE.md).

A study team member read instructions to the participant (Supplementary Materials) covering the open-ended clinical scenarios and the agent’s capabilities, then showed the template application and the chat window for plain-language requests. The participant took remote control and worked with the agent for up to 30 minutes (Figure 1). The study team recorded every interaction with the participant and the application.

**Figure 1:**
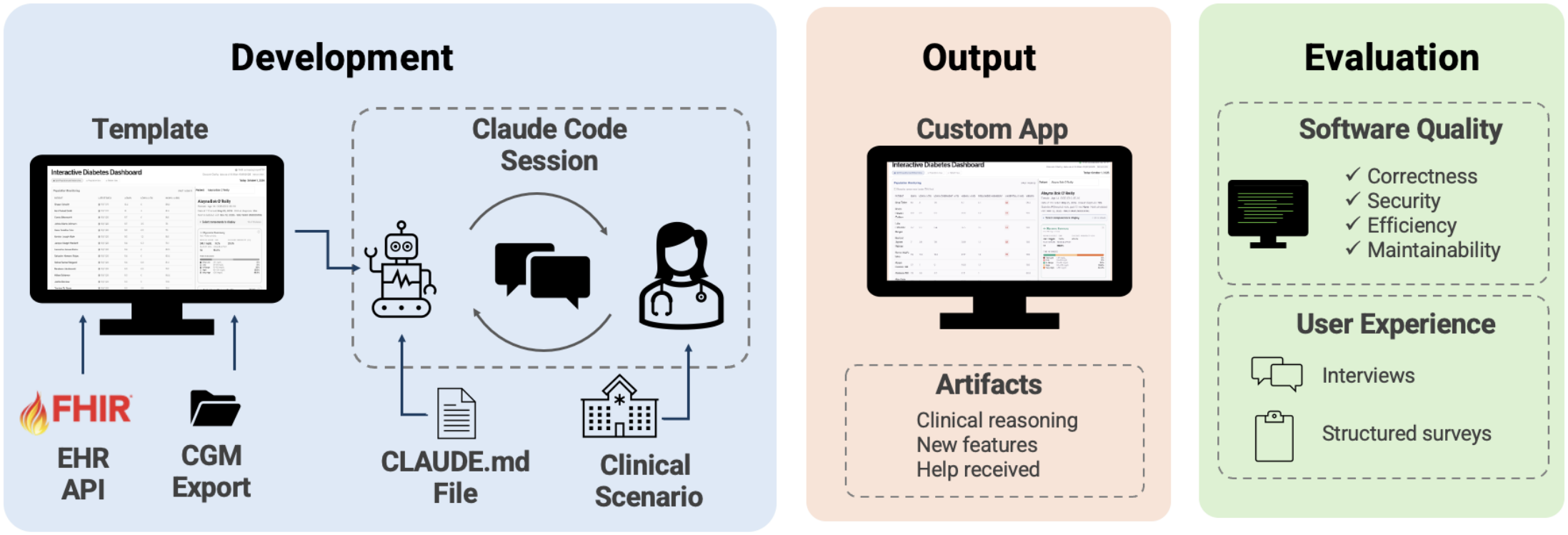
Study Overview. Each session began with a clinician being given a clinical scenario and an agent being given a template application and a CLAUDE.md file containing instructions for the agent. Clinicians used the agent to modify the template application into a custom application. Session artifacts were recorded for analysis.

### Template App Design and Synthetic Data

We built a template panel management application with a population view beside a patient view (Supplementary Figure S1). Physicians who were not endocrinologists advised on the design, so that it would not reflect a diabetes clinician’s preferences. The template showed the available data plainly: a population table with the glucose management indicator (GMI)^7^ and consensus metrics for hypoglycemia and hyperglycemia,^8^ and a patient view with EHR and CGM components, including those of an Ambulatory Glucose Profile report.^9^

We generated synthetic EHR data for 200 patients aged 2 to 18 years with a pediatric T1D module that we added to Cumulus-Sim,^10^ a tool built on the Synthea^11^ patient generator that outputs simulated pediatric histories as Fast Healthcare Interoperability Resources (FHIR) resources. We matched each patient to up to 180 days of published synthetic CGM data.^12,13^ EHR data were served through a FHIR^14^ API, the interface certified EHRs are required to provide.^15^ CGM data were supplied as patient-level CSV files, similar to a CGM portal export.

### Analysis

We characterized the features built using Feature-Oriented Domain Analysis (FODA), defining a feature as “a prominent or distinctive user-visible aspect, quality, or characteristic of a software system or systems.”^16^ The study team coded features and feature types from session recordings and the applications, and recorded the data each feature used. Standardized CGM metrics excluding wear time^8^ were grouped as clinical CGM metrics; sensor wear time and other derived CGM features were assigned their own categories (Supplementary Materials). Participants completed a structured post-session survey and interview on their experience, future uses, and confidence in the application. We conducted an inductive and iterative analysis of the survey responses and interview transcripts.^17^ Two members of the study team assigned excerpts to subthemes across four themes: experience, clinical integration, trust, and considerations for adoption. We categorized each interaction between the study team and a participant, defined as a study team’s comment or response to a question. The Supplementary Materials describe all coding processes in detail.

Software engineers evaluated every application against criteria proposed for large language model-generated code: functional correctness, security, maintainability, and efficiency^18^ (Supplementary Table S1). Review combined manual checks with automated checks in GitHub Actions. Accessibility was out of scope.

## Results

### Participants

Of the eight participants, five were pediatric endocrinologists, and three were diabetes nurse educators (one also a nurse practitioner) (Supplementary Table S2). All had 6 or more years of clinical experience treating patients with diabetes, and four had more than 15 years. Seven said they review CGM data between visits only when alerted or contacted about a patient; one reviews data when time permits. None agreed that they could sort or filter their panel to identify patients in need. Four reported no coding background, two rated themselves beginner, one intermediate, and one advanced. Five had never used a coding agent, and six had never created a customized report, dashboard, or data visualization for clinical work.

### Custom applications

Coding sessions lasted a mean of 26 minutes 52 seconds (range, 16:34 to 30:03; Supplementary Table S3). Participants built 79 features, a mean of 9.9 per session (range, 6 to 16) (Figure 2A-B; examples in Figure 3). Of these, 59 (75%) were in the population view, 18 (23%) in the patient view, 1 in both, and 1 was a scheduled task that sent a notification. The most common feature types were new columns (38 features, in all eight sessions), edits to patient view components (10 features, in four sessions), and population table filtering options (9 features, in four sessions).

**Figure 2:**
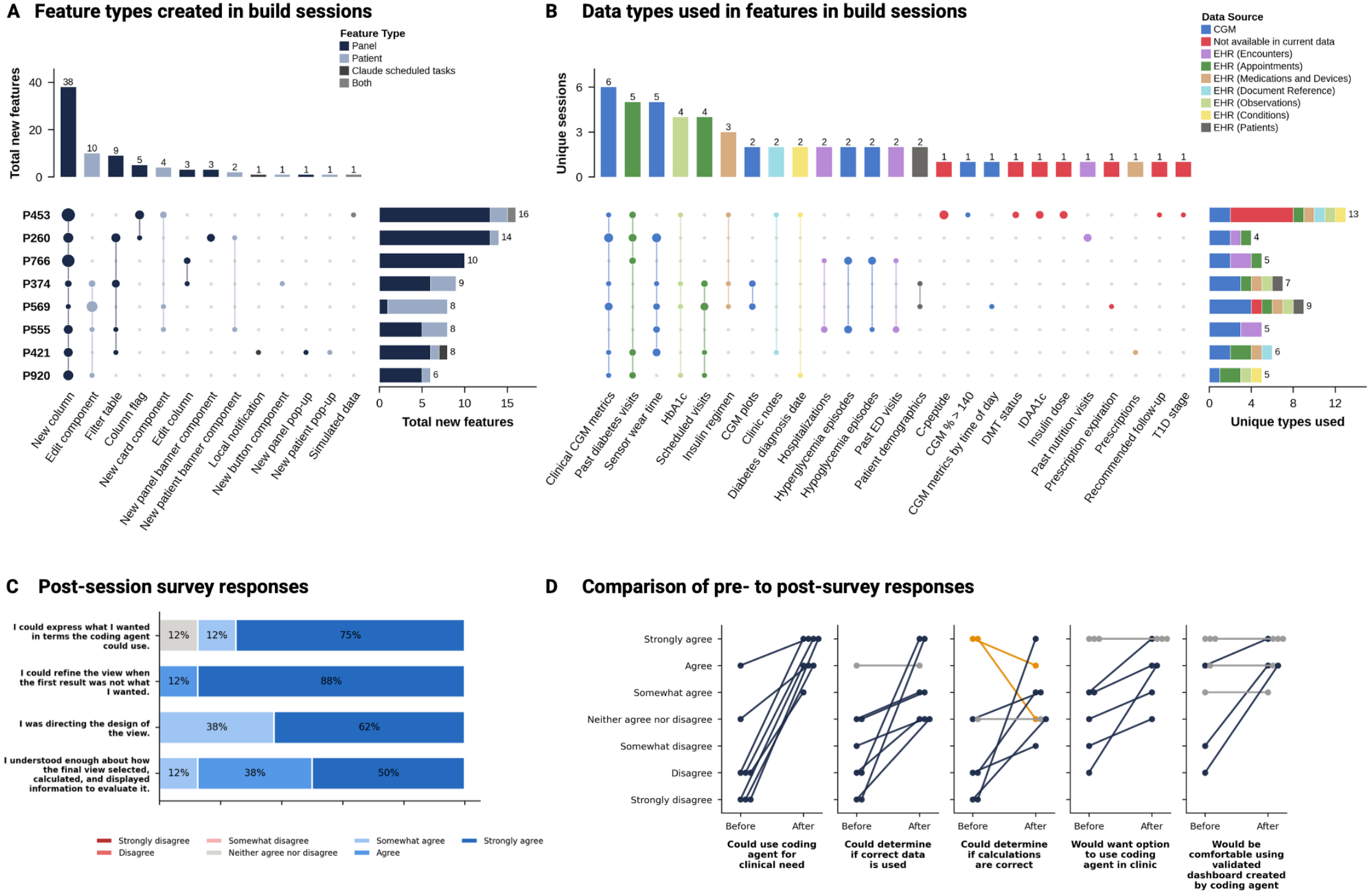
Characterization of the features built by participants during the sessions. A) New feature types and categories by participant. B) Data types used in the features, by participant. C) Participant assessment of the build session (post-session survey). D) Views on the coding agent, comparing responses to the identical statements on the pre-session survey and post-session survey. Statements shown are abbreviated; the full statements from the surveys are in Supplementary Materials.

**Figure 3:**
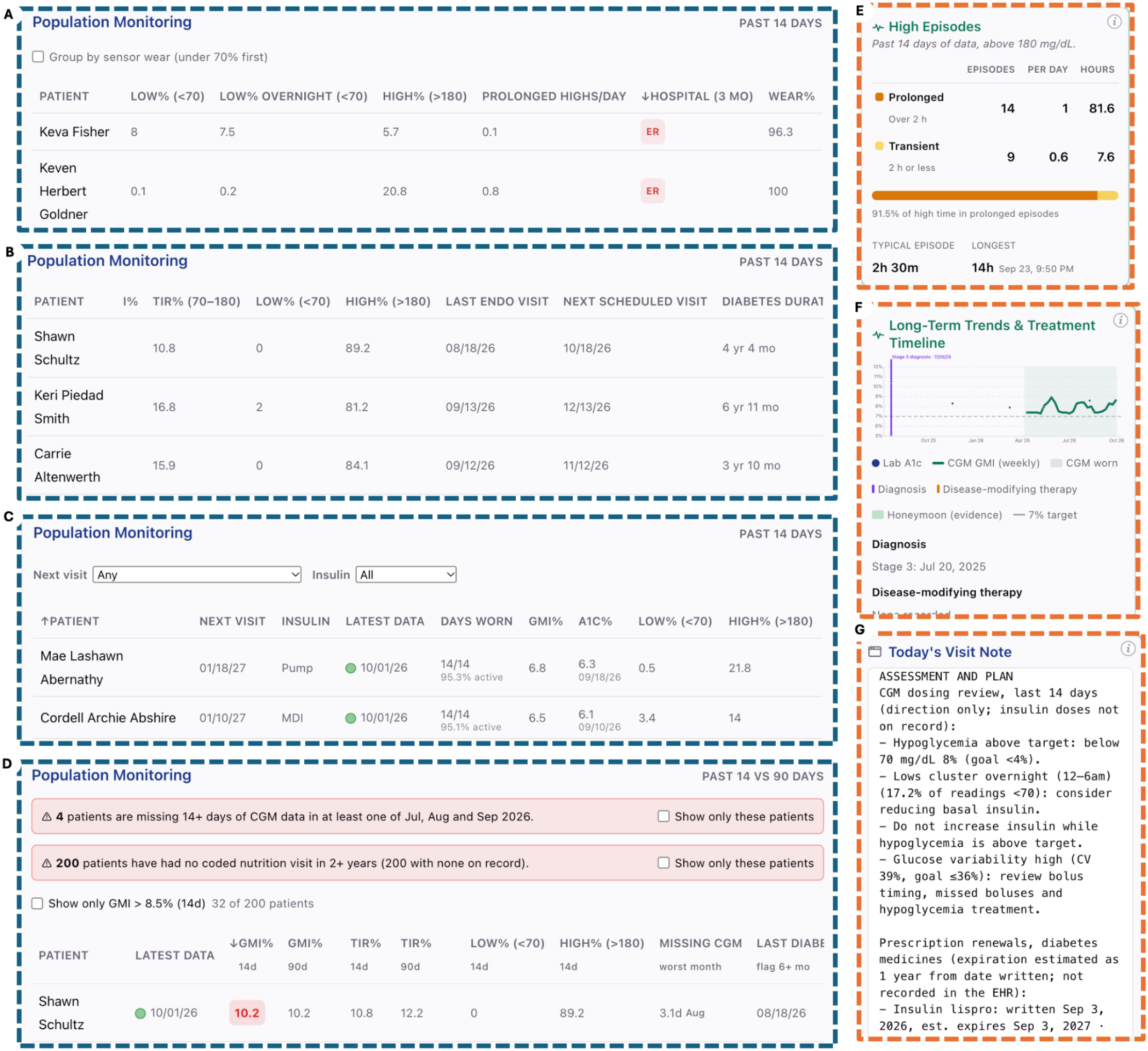
Examples of application edits made during sessions hosting synthetic patient data. Panels A-D show edits made to the Population Monitoring table. A) Examples of features added include an overnight low column, a column indicating past diabetes ED visits, counts of prolonged hyperglycemia, and the option to group by wear time <70%. B) Examples of features added include the date of the last visit, the date of the next visit, and duration with diabetes. C) Examples of features added include the option to filter by next visit date and insulin regimen, with columns for days worn and last HbA1c. D) Examples of features added show banners for patients with missing data and missing past nutrition visits and a comparison of CGM stats from 14- vs 90-day windows. Panels E-G show new components added to the patient view. E) A new component to see high glucose episodes, differentiated by length. F) A new component to track long-term trends. G) A new component to draft notes, pulling in EHR data and automated insulin update suggestions based on CGM data.

In three sessions, the agent built features beyond the intended scope. In one, at a participant’s request, Claude created a scheduled task on the computer running it that sent a notification every Monday listing patients with missing data. In another, a participant asked for automated insulin dosing adjustments based on CGM data, and Claude built rule-based dosing (Figure 3G). In a third, the participant directed Claude to simulate data for fields that were not in our synthetic data.

Participants used a mean of 6.8 data types per session (range, 4 to 13) and 25 distinct data types overall. The most common were clinical CGM metrics (six sessions), CGM wear time (five), past diabetes visits (five), scheduled visits (four), and HbA1c (four).

The study team most often interacted with participants about Claude functionality (seven sessions), the template application (six), data availability (five), and session instructions (four) (Supplementary Figure S2). The team never took control of the screen or told participants what to type or build. Five participants described the help as brief orientation or clarification, and three as occasional help phrasing a request or resolving a problem (Supplementary Table S4).

### Sentiment

In the post-session survey (Figure 2C), six participants strongly agreed that they could express what they wanted in terms the coding agent could understand, one somewhat agreed, and one was neutral. All eight agreed that they directed the design of the view, with five strongly. Agreement that they could use a coding agent to create a view reflecting a clinical data need rose for all participants after the session, but two were less sure than before that they could tell whether calculations were correct (Figure 2D). Seven would want the option to use a coding agent to customize how they view clinical information in practice.

In free-text survey responses and interviews (Figure 4), participants reflected on the benefits of customization (five) and having different data sources in one place (six). Participants described trust in the coding agent because of its explanations (five), and recognized the difficulty in validating agent actions (six). For use in practice, participants said they would need assurance of accuracy (six) and patient privacy (three). Barriers to adoption included lack of protected or paid time (four), and participants expected adoption to vary by role (five) (Supplementary Materials).

**Figure 4:**
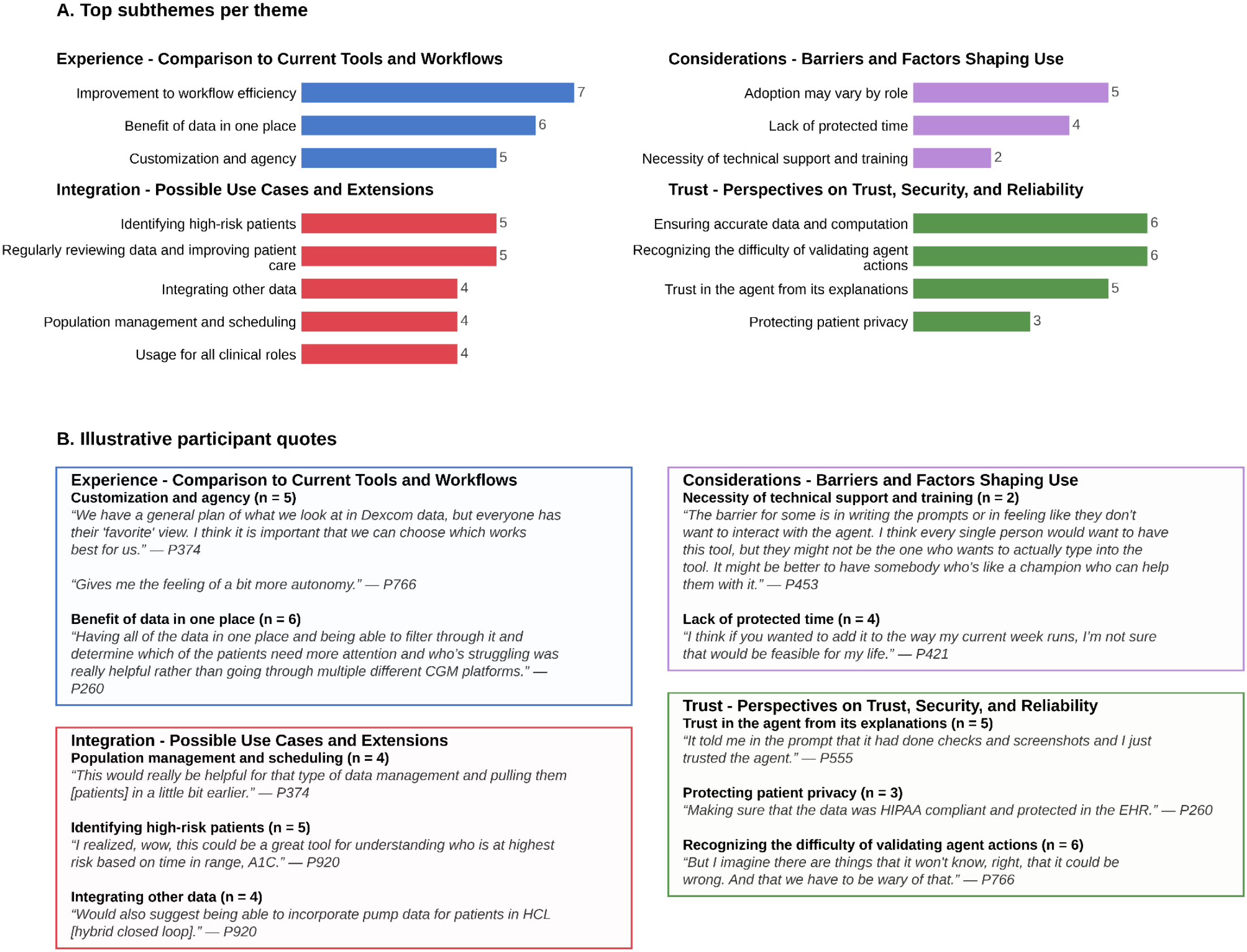
Participant sentiment and themes from interviews and open-ended survey responses. A) Subthemes from each theme by the number of participant sessions the subtheme appeared in. B) Illustrative quotes taken from either survey responses or session transcripts. All four themes and associated subthemes, definitions, and illustrative quotes are included in the Supplementary Materials.

### Software evaluation

All eight applications passed the security checks, type checking, and linting. Code-standards scores stayed close to the template’s, and test coverage rose in seven applications. On manual review, four applications handled data and computed metrics correctly. Three had unhandled edge cases, mostly timestamps that did not account for daylight saving time, and one had a data-handling issue related to the Claude scheduled task (Supplementary Table S5).

## Discussion

### Lessons Learned

Starting from the same template and the same data, eight clinicians built eight different applications. The differences reflect what information each clinician prioritizes and how each manages a panel, supporting the idea that coding agents may give clinicians a way to prototype interfaces that fit how they work.^2,3^ Four participants had no coding experience and still directed the agent to modify the application in a facilitated session, which suggests the approach does not require programming experience. The study team’s help mainly concerned the coding agent and the available data; no participant needed help proposing a clinical information need. Our findings suggest that applications clinicians customize with an agent, particularly those that combine data from separate sources, could fill a gap in clinical workflows.

Overreliance is a recognized safety concern with coding agents, where users believe code is doing something it is not.^19^ Because clinicians often trusted the agent’s explanations and several recognized the challenges in verifying its accuracy, engineers need to review clinician-built applications before use. The need is greater when the agent is used beyond its intended scope, which happened in three sessions. With real data, the scheduled task Claude created in one session could expose patient information. The rule-based insulin dosing feature could harm patients if used in care. Code review found errors in four of the eight applications, mostly unhandled edge cases. Clinicians who trust the agent’s explanations may not notice such errors. Accordingly, engineers need to place guardrails on agents, and clinicians need training on what the agent should and should not be asked to build.

### Limitations

The EHR data were synthetic Synthea^11^ patient histories in FHIR format. Synthetic data are appropriate for vibe coding, since the agent sees no patient information and clinicians see no records of patients who are not theirs. Real EHR data will differ in fields and completeness, so testing and validation on real data, including for edge cases, are a necessary next step before clinical use. Eight participants opted in from one division at one hospital and likely do not represent all clinicians who care for youth with diabetes. Participants were not asked to verify each feature, so we could not assess whether each feature matched what participants intended. Sessions were facilitated. Future studies should test feature-level correctness against clinicians’ expectations and independent building after training. Code quality likely depended on the CLAUDE.md instructions and the template code, both written with oversight from software engineers.

### Conclusion

Adding functions to an EHR usually takes rounds of work between software engineers and clinicians, which is slow and costly and yields one design for all users. Coding agents can reverse the order. Clinicians design the interface in plain language, and engineers verify the result. Providing clinicians with AI agents and engineer-designed starter templates with synthetic data, followed by engineering review and validation on real data before clinical use, is a promising approach.

## Acknowledgments

We thank Nathan Georgette for reviewing the template application and the synthetic data.

## Data availability

De-identified data produced are available upon reasonable request to the authors.

## Disclosure of AI Use

The first draft of this manuscript was written by the authors. Claude (Anthropic) and ChatGPT (OpenAI) were used under the authors’ direction to suggest edits, shorten passages, and draft revised wording, which the authors reviewed and edited. The authors designed the study, revised all drafts, verified all statements and references, and take full responsibility for the content.

