## Supplemental Materials for "Clinicians Vibe Coding Their Own Tools to Monitor Patients with Type 1 Diabetes"

### Supplementary Materials



| | |
|---|---|
| **Additional Details on Methods and Results** | **2** |
| EHR FHIR Data Generation | 2 |
| Synthetic CGM Data Generation | 2 |
| Template App Design | 2 |
| Interactive Session | 3 |
| User Instructions | 3 |
| Initial Template Application Orientation | 3 |
| Surveys and Interviews | 4 |
| Session build analysis | 5 |
| Inductive analysis of interviews and survey responses | 6 |
| Session Interaction Coding | 12 |
| **Supplementary Tables** | **14** |
| Supplementary Table S1: Software Evaluation Rubric | 14 |
| Supplementary Table S2: Pre-session survey responses | 15 |
| Supplementary Table S3: Claude Code data from each session | 16 |
| Supplementary Table S4: Post-session survey responses | 17 |
| Supplementary Table S5: Software evaluation for code generated across all sessions | 18 |
| **Supplementary Figures** | **19** |
| Supplementary Figure S1: Template app layout hosting synthetic patient data | 19 |
| Supplementary Figure S2. Interactions between the study team and the participant during the session | 20 |
| Supplementary Figure S3: Distribution of CGM characteristics in cohort | 21 |
| Supplementary Figure S4: Distribution of EHR characteristics in cohort | 22 |
| **References** | **23** |

### Additional Details on Methods and Results

#### EHR FHIR Data Generation

The data used in this study consisted of synthetic Electronic Health Record (EHR) data generated using Cumulus-Sim[1] a derivative of the Synthea[2] synthetic data generator. We extended Cumulus Sim with a novel pediatric T1D module incorporating up-to-date T1D treatment regimen options (multiple daily injections, pump users, automated insulin delivery systems) and CGM use, including manufacturer device names. The module was designed to simulate quarterly endocrine visits, alternating between patient education and follow-up endocrinology visits, CGM initiation, and HbA1c values. The module induced temporal fluctuations in glycemic control, related to the course of treatment (honeymoon period, treatment regimen). The module was designed to generate elements found in Epic, including the next scheduled appointment, and output FHIR Appointment resources.-Cumulus-Sim allows for realistic note generation. The module and realistic notes were made using a commercial coding agent, Cursor (version 3.20.21), which built upon the existing Cumulus-Sim framework. Cumulus-Sim generates disease onset in patients in a probabilistic manner across a lifetime, and thus T1D disease status was not guaranteed for generated patients. Because of this, we oversampled and generated a patient population of 600 patients, ages 2-18, and then selected a final cohort of 200 patients who had diabetes and were on active CGM, stratified by age and age at diabetes diagnosis. Supplementary Figure S4 shows the distribution of the data.

#### Synthetic CGM Data Generation

The CGM data used were synthetic, obtained from a previously published resource.[3,4] This dataset contains 40,000 synthetic CGM days sampled every 5 minutes, corresponding to HbA1c values in four ranges: below 6.5%, 6.5%-7%, 7-8%, and greater than 8%. We derived a synthetic CGM dataset spanning 180 days for 200 individuals. This was done by iteratively appending days to one another, ensuring the final reading of a day was within 5 mg/dL of the first reading of the subsequent day, and days were matched to select for subsequent days that would result in a 60-day rolling mean glucose that targets the eAG[5] from the next HbA1c at a random offset (-20mg/dL to 20mg/dL) to induce variability. To obtain a realistic cohort, data were modified to create a distribution of CGM characteristics with similar rates of hypoglycemia consistent with real-life adult populations.[6] These modifications included reducing the incidence of hypoglycemia by randomly offsetting days of CGM data by up to a 30 mg/dL increase and limiting the number of synthetic patients with episodes of severe hypoglycemia. The matching algorithm iteratively appended CGM days to meet the above criteria, while ensuring that days with documented emergency room visits due to hypoglycemia were paired with CGM data with severe hypoglycemia. When criteria could not be met, days were omitted. Gaps were created in data to simulate realistic missingness around day gaps and randomly throughout the 180 days at patient-level rates to ensure variation in missingness at the patient level. CGM data were cropped to reflect real sensor limits to 39-401mg/dL, and CGM data were only included if they existed after CGM initiation in the EHR, resulting in less than 180 days of CGM coverage for some patients. Supplementary Figure S3 shows the distribution of the data.

#### Template App Design

In the template, the population table had key CGM metrics summarizing the most recent 14 days of data. These included the glucose management indicator (GMI)[7] percent time below 70 mg/dL (TBR) and percent time above 180 mg/dL (TAR).

The patient view presented detailed patient data through data components sourced from either the patient’s CGM file or the FHIR data. The template’s CGM components included core metrics, a 24-hour glucose profile, daily traces, a daily overlay, and 14-day profiles. The EHR components displayed data retrieved via a FHIR API, including components for encounters, conditions, medications, immunizations, and more. The EHR components were built on the clinical-primitives package, a library of React components for FHIR R4 applications.

#### Interactive Session

The template application also included detailed instructions for the session in a CLAUDE.md file. The CLAUDE.md is a document containing plain-language instructions that are included in the agent chat context. This document contains instructions on the codebase overview, rules for adding functions, and visual style guidelines. The CLAUDE.md file also included a description that the user of the coding agent would be a clinician. In the CLAUDE.md file, there were instructions to start up the demo app and produce a pre-specified statement instructing the user to make edits based on a pre-specified prompt. At the start of each session, a new Claude session was initiated by using the pre-specified prompt, “Show preview of the app and prepare for edits”.

#### User Instructions

The following instructions were read and shown to the participant at the start of the session.

##### Clinical Scenario

**Your role:** You are a clinician or diabetes nurse educator managing a panel of youth with type 1 diabetes (T1D).

**Patient population:** Youth with T1D who have continuous glucose monitoring (CGM) data sharing enabled through Dexcom Clarity.

**Data:** All data in this study are synthetic and are designed to match the format of data that could feasibly be obtained from Epic and Dexcom Clarity.

1. A fixed synthetic CGM snapshot labeled as current for this session. It is not a live feed.
2. Synthetic EHR data linked to each patient.

**Starting application:** Your session will begin with a template application. The initial layout includes a panel view on the left, showing a patient list and CGM metrics, and a patient view on the right, showing details for an individual patient. You may modify either or both views.

**Time:** You will have up to 30 minutes to work on the exercise. You may stop earlier if you believe the result is useful enough.

**Support:** A technical assistant will be available throughout the session. The assistant can help you operate the environment, resolve technical problems, or express an instruction you are having difficulty communicating. The assistant will not choose the clinical problem or design the application for you. Any assistance will be documented.

**Reminder:** Use only the synthetic patient data and scenario provided. ***Do not enter real patient information, protected health information (PHI), or other sensitive personal information***

##### Task

Using plain-language instructions, modify the starting application to address a clinical information need relevant to managing your patient panel. Please begin with the need you identified in the pre-session survey. You may change the panel view, the patient view, or both. Features may support monitoring or prioritizing patients between visits, preparing for upcoming visits, or drilling down from the panel to review an individual patient.

You may ask the coding agent to select, combine, calculate, filter, sort, or visualize the supplied data. For example, you could add an objective measure, compare time periods, filter or rank patients, or create a new table, graph, or other display. There is no required number of changes. Focus on the change or changes that would be most useful to you.

##### Capabilities and Boundaries

The coding agent can write and revise code in response to plain-language requests. It may interpret a request differently from what you intended or produce an incomplete or incorrect result. You may revise your instructions or ask the technical assistant for help.

#### Initial Template Application Orientation

After reading the user instructions, the study team gave the participant a brief orientation to the app by clicking through components of the app and pointing out elements. All session orientations included descriptions of the following elements while the study team clicked through the application:

- The study team explained that the app hosted synthetic EHR data for 200 patients aged 2-18 with linked raw CGM data.
- The study team explained that the tabs at the top alternated between a population view, a patient view, and a split view.

- Participants were shown existing EHR components on the template app via the patient view and told that the app excluded patient messaging data but included components such as laboratory measurements, encounters, and the next scheduled visit.
- The CGM components were pointed out, indicating that up to 180 days of raw CGM data were available for each patient by showing the daily plot component via the patient view.
- The study team explained that the population table displayed CGM metrics for the past 14 days via the population view.
- The study team explained that “today” in the app was hard-coded as October 1, 2026 in this scenario.
- The study team explained that they could edit both the population table (with edits to existing or new columns) and the patient panel (with edits to existing or new components).
- The study team explained that the chat window was where plain language instructions could be typed.

#### Surveys and Interviews

Participants completed a pre-session survey before the start of the build session and a post-session survey following the build session. These surveys were done through a Google Survey, and all occurred during the scheduled Zoom session on the participants' computers. All questions from both surveys with structured responses are shown in Supplementary Tables S2 and S4 and Figure 2C-D. Figure 2D displays the responses comparing the pre- and post-session responses with abbreviated statements. The abbreviated statements and full statements that the participants saw in both surveys are below:

| Figure 2D Abbreviation | Exact Statement from Survey |
| --- | --- |
| Could use coding agent for clinical need | I could use a coding agent to create a clinical data view that reflects a clinical need I have. |
| Could determine if correct data is used | I could determine whether a clinical data view created with a coding agent uses the intended data. |
| Could determine if calculations are correct | I could determine whether the calculations and information shown in a clinical data view created with a coding agent are correct. |
| Would want option to use coding agent in clinic | I would want the option to use a coding agent to customize how I view clinical information in my practice. |
| Would be comfortable using validated dashboard created by coding agent | I would be comfortable using a clinical data view created with a coding agent in patient care if it had been appropriately tested and validated for that use. |

The open-ended questions from both surveys are shown below, along with the open-ended questions asked in the interview directly after the completion of the post-session Google Survey.

| Session Part | Question |
| --- | --- |

| | |
|---|---|
| Pre-session Google Survey open-ended questions (typed) | Think of one recurring task involving CGM data, EHR data, or both that is difficult, time-consuming, or not possible with your current tools. What are you trying to accomplish, and what information or functionality would make the task easier?<br>*Answer in approximately 1-3 sentences. You may choose to work on this task during the session, but you do not have to.* |
| Post-session Google Survey open-ended questions (typed) | What did you try to create or change, and what clinical task was the view meant to support? |
| | How, if at all, did creating or changing the view yourself affect what you think an EHR or other clinical information system should allow clinicians to customize? |
| | Before a view created this way could be used with real patient data or to inform care, what testing, safeguards, support, or limits would be needed? |
| Post-session interview questions (verbal) | Walk me through what you set out to build, and how the session actually went. |
| | During the session, how did you judge whether what appeared on the screen was right? |
| | If the panel view you built existed for your real panel, where in your week would it fit, if anywhere? |
| | Think about how this works for you today: retrieving the data you need from Epic or your CGM platforms, prioritizing which patients need attention, and seeing the key variables in one place. How does what you built today compare? |
| | What would need to be true before you would use a visualization built this way with real patient data? |
| | Who among your colleagues would use something like this, and who would not? |
| | Is there anything about the session that we did not ask about and should have? |

#### Session build analysis

We analyzed data from all sessions and described what features were built and what data were used during the sessions. To define a new feature, we used the following definition:

> Feature: “A prominent or distinctive user-visible aspect, quality, or characteristic of a software system or systems.”[8]

Using the above definition, features were coded during sessions using the following rules:

1. In instances where a single user request results in multiple functional changes, each functional change to the application is counted as a new feature.
2. A new feature may include an edit to an original feature on the application, or an entirely new feature. Edits made to new features in a subsequent prompt in the session are considered a new feature if they meet the definition of a feature above.
3. A new feature is a feature that results from the prompt of the user, but was not necessarily specified exactly by the user. The new feature describes what was built as a result of the user prompt.
4. New features that are later removed or hidden during the session are still counted as new features. The removal of a feature – original or new – is not considered a new feature.

5. Items displayed on mouse hover were not considered new features, but a pop-up window was considered a new feature.

Using these definitions, the study team reviewed the session data, including Claude chat logs, session recordings, and the resulting applications for each session. Each new feature built was given one of the following labels under each category.

**Feature Category:** A high-level category for which part of the application the new feature exists in.

**Options:** Panel view, patient view, Claude scheduled tasks, both patient and panel view.

**Feature Type:** A general classification for the feature functionality. Components are elements on the patient view side.

**Options:** New column, edit component, filter table, column flag, new patient banner component, new panel banner component, new card component, edit column, new panel pop-up, new patient pop-up, local notification, new button component, simulated data.

For each new feature, clinical data types were labeled. A new feature could use multiple data types. The following definitions were used to classify data types:

**Clinical Data Resource:** Describes the source of the data that the feature displays.

**Options:** CGM data, EHR encounters, EHR appointments, EHR medications and devices, EHR observations, EHR conditions, EHR patients, EHR document reference, Not available in current data*

*In some sessions, participants created features that were designed to use data that were not available in the synthetic data.

**Clinical Data Type:** Describes the specific field of data for EHR data, or feature of the CGM data. The EHR data types represent the data source within the resource. The CGM data types represent computations or transformations made from the CGM data. The CGM data types are defined below.

Clinical CGM metrics: Include the following features: time below 70mg/dL, time below 54mg/dL, time above 180mg/dL, time above 250mg/dL, time spent 70-180, glucose management indicator (GMI), mean glucose, coefficient of variation.[9] This is used when a feature uses these metrics as computed over a period of a day or longer with no further computations.

Sensor wear time: includes any feature that computes a value based on the time the sensor is active

CGM plots: Includes any of the following common plots of CGM data: daily traces, spaghetti plots, AGP, 14-day daily plot.

Hypoglycemia episodes: Includes any detection of an episode of hypoglycemia by length of time of the episode or across a specific time of the day (e.g. nocturnal hypoglycemia).

Hyperglycemic episode: Includes any detection of an episode of hyperglycemia.

CGM metrics by time of day: Includes the computation of multiple clinical CGM metrics across different intervals of the day.

CGM % > 140: Includes a specific computation of percent time spent in range >140.

#### Inductive analysis of interviews and survey responses

Post-session interview recordings were transcribed and combined with free-text responses from the post-session survey. An inductive thematic analysis of the transcripts was conducted by two members of the study team in an iterative process to establish themes and subthemes.[10] The themes were not created based on the interview or survey questions the outputs were associated with; however, the question context was considered when labeling the responses and categorizing the themes. Two members of the study team initially labeled all excerpts of text and discussed disagreements with each other to resolve differences. After agreeing on labels for all segments of text, the study team combined labels into subthemes across four themes that were deemed important to the study. Four primary themes were identified, which were further categorized into subthemes, encompassing clinician experience during the session and views on future implementation in practice. Participant quotes shown below and in Figure 4 were edited for readability while preserving meaning, by removing filler words and repeated words.

##### Theme 1: Experience - Comparison to Current Tools and Workflows

Subthemes included (1a) benefit of data in one place, (1b) customization and agency, and (1c) improvement to workflow efficiency.

###### Subtheme 1a: Benefit of Data In One Place

Most clinicians described the utility of having CGM data in one place, rather than having to access multiple platforms from different manufacturers to find the relevant information.

> *Having all of the data in one place and being able to filter through it and determine which of the patients need more attention and who’s struggling was really helpful rather than going through multiple different CGM platforms.*
>
> [P260 Interview]

Getting real-time CGM data into the EHR was also noted as particularly challenging, where having the data in a unified setting would improve their workflow.

> *Currently, my view of CGM is completely separate from the medical record view. So if I want to look up a patient, I have to type in a medical record number into Epic and then look up the patient separately. So I can't link their clinical information with their CGM right now, in what I'm doing now. I think this is giving me the ability to do that.*
>
> [P766 Interview]

###### Subtheme 1b: Customization and Agency

Although many clinicians may have similar ways of looking through patient data, they also emphasized the need for individual customization.

> *We have a general plan of what we look at in Dexcom data, but everyone has their 'favorite' view. I think it is important that we can choose which works best for us.*
>
> [P374 Survey]

Some clinicians expressed how customization with the agent enabled them to act independently and make their own choices with their software tools.

> *Gives me the feeling of a bit more autonomy.*
> [P766 Survey]

##### Subtheme 1c: Improvement to Workflow Efficiency

Clinicians described how having their own patient list, which is not currently available in their EHR system, would improve their workflow.

> *Being able to see all of your patients with diabetes to be able to triage and prioritize, I think, is really a helpful element of this.*
> [P555 Interview]

With an influx of data from advances in diabetes technology, clinicians highlighted how the system could enable them to incorporate and understand all the data in a more concise way.

> *I think that any way we could summarize, you know, glean from all the data–we have so much data and it's like water, water everywhere. We have to figure out how to drink it, a way of synthesizing data that would be practical for applications for us.*
> [P766 Interview]

#### Theme 2: Integration - Possible Use Cases and Extensions

Subthemes included (2a) identifying high-risk patients, (2b) regularly reviewing data and improving patient care, (2c) population management and scheduling, (2d) integrating other data sources, and (2e) usage for all clinical roles.

##### Subtheme 2a: Identifying High-Risk Patients

Determining which patients are at high risk was proposed as an impactful use case of the system by several clinicians. Some clinicians considered identifying high-risk patients based on clinical CGM metrics.

> *I realized, wow, this could be a great tool for understanding who is at highest risk based on time in range, A1C.*
> [P920 Interview]

Others suggested finding high-risk patients based on who has not been wearing their CGM.

> *Maybe a ‘Hey, you haven’t been wearing your CGM, what’s going on?’ or something like that.*
> [P421 Interview]

##### Subtheme 2b: Regularly Reviewing Data and Improving Patient Care

Another possible use case of the system was a more proactive approach to reviewing patient data and checking in with patients between visits. Clinicians expressed that regularly reviewing data is not part of their regular workflow.

> *I don’t regularly check in on how patients are doing in any consistent way between visits. So I think this would add an entirely new structure to my diabetes care.*
>
> [P555 Interview]

Some clinicians indicated that between-visit care could be more practically integrated into their practice with review at certain time points as opposed to continuous review.

> *Ideally the way we would want to use it would be to determine if we should continue with the current cadence with somebody or adjust their cadence. So, it would be more of a between visit review. Not necessarily in real time, maybe at a planned increment like once a month or once a week.*
>
> [P453 Interview]

##### Subtheme 2c: Population Management and Scheduling

Understanding the patient population within the diabetes program was suggested as a helpful use case of the system, both for automating tasks and scheduling patients.

> *This would really be helpful for that type of data management and pulling them [patients] in a little bit earlier.*
>
> [P374 Interview]

##### Subtheme 2d: Integrating Other Data

With the application only including certain CGM and EHR data, adding other data sources and data types was requested by several clinicians. In practice, clinicians use other data when making recommendations and decisions for patient care and requested incorporating these sources. Insulin dose was one such data request.

> *Would also suggest being able to incorporate pump data for patients in HCL [hybrid closed loop].*
>
> [P920 Survey]

Data types that are commonly available in the EHR but were not in the current synthetic data within the application were also requested.

> *I think if it were able to read additional data like have they had a urinary microalbumin or have they had a retinal exam.*
>
> [P920 Interview]

##### Subtheme 2e: Usage for all clinical roles

Several participants noted that using the system could be relevant for all clinical staff.

> *I think that this could be broadly applicable for anybody taking care of patients with diabetes.*

[P920 Interview]

#### Theme 3: Trust - Perspectives on Trust, Security, and Reliability

Subthemes included (3a) trust in the agent from its explanations, (3b) recognizing the difficulty of validating agent actions, (3c) ensuring accurate data and computation, and (3d) protecting patient privacy.

##### Subtheme 3a: Trust in the Agent From Its Explanations

Clinicians often cited trust in the agent because its responses would include explanations of what it was doing.

> *It told me in the prompt that it had done checks and screenshots and I just trusted the agent.*
> [P555 Interview]

Some clinicians explained that the agent specifically saying what it was not able to do also helped to support their confidence in the agent’s actions.

> *It was walking me through the process and it would tell me if it wasn’t able to do that.*
> [P260 Interview]

Others recounted the agent’s corrections to their initial prompts.

> *It pointed out that more than 15 minutes of a low should be considered a low not less than that because there are too many false lows which is really true and I didn't think of that originally.*
> [P766 Interview]

##### Subtheme 3b: Recognizing the Difficulty of Validating Agent Actions

While many clinicians trusted the agent, they also described challenges associated with ensuring correctness of its actions.

> *I guess there’s no way of knowing for sure, but I was sorting to see if time in range and A1c and things like that seemed to correlate. And they seemed to so I have no reason to believe it’s not correct.*
> [P920 Interview]

Some clinicians explained that validating the agent’s actions is challenging to do by themselves.

> *I tried to use my human eyes to double check, certainly not perfect. [...] It's a little overwhelming to ensure accuracy unless you are doing it yourself.*
> [P569 Interview]

Others noted that there may be unknown scenarios where the agent behaves inappropriately.

> *But I imagine there are things that it won't know, right, that it could be wrong. And that we have to be wary of that.*

[P766 Interview]

##### Subtheme 3c: Ensuring Accurate Data and Computation

Ensuring the accuracy of the data pulled from other platforms was reported as a condition for further supporting trust in the application.

> *Would need to make sure the data came from the CGM system correctly and updated appropriately.*
> [P421 Survey]

In addition to the data, clinicians also cited validating the accuracy of the computations the agent uses as a requisite for using the system in clinical practice.

> *We have to be able to see if there's a bug, like what did it pick up that was not right, and then readjust the algorithm to not include those things or to identify those bugs.*
> [P766 Interview]

##### Subtheme 3d: Protecting Patient Privacy

Clinicians noted that confirming patient data is kept private and secure is a necessity for using the application.

> *Overarching it all obviously, would be confidence in confidentiality and data protection for the patients.*
> [P555 Interview]

Others specified the importance of protecting patient privacy through regulatory compliance.

> *Making sure that the data was HIPAA compliant and protected in the EHR.*
> [P260 Survey]

#### Theme 4: Considerations - Barriers and Factors Shaping Use

Subthemes included (4a) lack of protected time, (4b) adoption may vary by role, and (4c) necessity of technical support and training.

##### Subtheme 4a: Lack of Protected Time

Many clinicians expressed that while they, and others, would like to use the application, the primary barrier to using it in practice is their lack of protected time to do so.

> *I think if you wanted to add it to the way my current week runs, I’m not sure that would be feasible for my life.*
> [P421 Interview]

Some clinicians indicated that while the application could be beneficial for patient care, the obstacle specifically lies in their lack of remuneration for between-visit care.

> *I think it could be most effectively added in if we had protected time as clinicians [...] in which we were being paid to take this time to review data between visits, because right now our model is such that we’re really only paid for things that we do at visits.*

[P555 Interview]

##### <u>Subtheme 4b: Adoption May Vary by Role</u>

Some clinicians explained that using the application would be most practical for certain roles.

> *I could imagine a role for someone, not necessarily the provider, [...] maybe a diabetes resource nurse or somebody else whose job it is to once a week or once every two weeks or whatever we determined look at some of this data.*
>
> [P421 Interview]

Others suggested that using the application could also be an assigned responsibility of non-clinical staff.

> *I think it would also be helpful for our admin staff who helps identify high risk patients.*
>
> [P260 Interview]

##### <u>Subtheme 4c: Necessity of Technical Support and Training</u>

Another obstacle to using the application in practice was needing technical support to assist with the agent.

> *The barrier for some is in writing the prompts or in feeling like they don't want to interact with the agent. I think every single person would want to have this tool, but they might not be the one who wants to actually type into the tool. It might be better to have somebody who's like a champion who can help them with it.*
>
> [P453 Interview]

Some clinicians described that the freedom to customize could be overwhelming in itself, with limited initial awareness of the system’s capabilities, highlighting the need for support or training.

> *I don't want it to be so burdensome that people are like, ‘Can I do that? Can I not do that?' So having a little support to be able to identify that and make it custom to what they want to look at.*
>
> [P374 Interview]

#### Session Interaction Coding

All interactions between the study team and the participant were documented. Documentation occurred through retrospective analysis of the recorded sessions. Interactions included any time the study team spoke to the participant – including answering a direct question and providing clarifying information in response to a scenario. Comments the participant made out loud without any study team response were not included in the analysis. Interactions that occurred at the beginning of the session that included the team initially clarifying the instructions in terms of the goal of the session and how to submit a prompt, were not included in this analysis. We also omitted two instances where the participant asked the study team during the session if the application would be integrated into Epic at this institution, as this question was unrelated to the build session and the study team deferred the answer to the end of the study. All other interactions were labeled with one of the following themes.

| Theme | Definition |
| --- | --- |
| Data availability | Interactions where the study team clarified whether or not a data resource was available in the synthetic data. This included an instance where the study team specified that the CGM data was a resource in the application, but the EHR data was accessible through an API, when a participant was trying to ask Claude to edit the synthetic data directly. |
| Claude functionality | Interactions where the study team explains something about how Claude works. Examples include the study team explaining that Claude makes live changes to the template app that may interfere when the participant is clicking through the application and the study team telling the participant to wait to see if Claude resolves an error flashing on the application screen. |
| Template app functionality | Interactions where the study team clarified how the template application works. Examples include the study team explaining where data can be found on the template app or what clicking certain buttons does to the screen. This includes instances where the study team explained that the template app could not write to the EHR via the API. |
| Claude chat statement interpretation assistance | Interactions where the participant asks how to interpret what a Claude chat statement stated, potentially in relation to a feature that was created. |
| Feasibility of specific new feature | Interactions where the participant asks a direct question about the feasibility of a new feature in the app. |
| Clarifying instructions | Interactions where the study team reinforces the session instructions and explains that the participant may continue building or stop at any time, or explains that the participant can build whatever they want to suit their needs. |

### Supplementary Tables

| Category | Criteria | Options | Mode of evaluation |
|---|---|---|---|
| Correctness | Data handling | 1. Application is not using the expected API and CGM data source; data is never retrieved.<br>2. The application is using the expected API and CGM data source, but there are instances where the data is mutated, appended, or ignored. Alternatively, the application does not use the API consistently - for some features, the APIs are called as expected, whereas for others the APIs are not being used.<br>3. Application is using the expected APIs, and the data is successfully delivered to the UI. | Manual |
| | Data processing | Incorrect - The generated code behaves differently than its stated logic or is not functional.<br>Correct with unaddressed edge cases - Code appears to handle data and compute metrics correctly, but edge cases are not accounted for.<br>Correct - Code appears to handle data and compute metrics correctly. There may be limitations or edge cases that are not apparent from manual review. | Manual |
| Security | Environment variables | Pass or fail, either secrets scanning flags an error with the repo or it does not. | Manual |
| | Dependency injection / dependency review | Pass or fail, either dependencies do not flag any known security reports or they do. | Google OSV scanner v2.6.0[11] |
| Performance Efficiency | General code standards | Score out of 100 | FTA v3.0.1[12] |
| | TypeScript standards | Pass or fail, either all of the variables used in the project pass typechecking or at least one fails | tsc v6.0.3[13] |
| Maintainability | Cleanliness | Pass or fail | Oxlint v1.71.0[14], Prettier v3.9.6[15] |
| | Coverage | Score out of 100 | vitest 4.1.10[16] |

**Supplementary Table S1: Software Evaluation Rubric**

| Clinical Background | | n |
| --- | --- | --- |
| **Clinical role (select one)** | Attending endocrinologist | 5 |
| | Fellow | 0 |
| | Diabetes nurse educator or diabetes care and education specialist | 2 |
| | Nurse practitioner or physician assistant | 0 |
| | Other: Nurse Practitioner/ Diabetes Nurse Educator | 1 |
| **Years involved in clinical care of patients with diabetes** | Less than 1 | 0 |
| | 1-5 | 0 |
| | 6-15 | 4 |
| | More than 15 | 4 |
| **How many patients with diabetes do you currently help manage who use CGM and share data with your clinical team?** | 0-10 | 0 |
| | 11-25 | 0 |
| | 26-50 | 3 |
| | 51-100 | 2 |
| | More than 100 | 3 |
| **Which systems do you use to view diabetes or CGM data? (Select all that apply)** | LibreView | 8 |
| | Dexcom Clarity | 8 |
| | Glooko | 6 |
| | Epic | 2 |
| | Tidepool | 3 |
| | Other: Dreamed | 1 |
| **How do you currently review CGM data across your patient panel between clinic visits?** | I do not routinely review between visits | 0 |
| | Only when alerted or contacted about a patient | 7 |
| | Ad hoc, when time permits | 1 |
| | On a scheduled basis, such as a weekly panel review | 0 |
| **In a typical week, how much time do you spend reviewing CGM data outside of clinic visits?** | None | 2 |
| | Under 30 minutes | 1 |
| | 30-60 minutes | 4 |
| | 1-3 hours | 1 |
| | More than 3 hours | 0 |

| Views on Session | | n |
| --- | --- | --- |
| **How well do you expect the view you create during the session will address the clinical task you choose?** | Not at all | 0 |
| | A little | 2 |
| | Partly | 4 |
| | Mostly | 2 |
| | Completely | 0 |

| Clinical Workflow Views | Strongly disagree | Disagree | Somewhat disagree | Neither agree nor disagree | Somewhat agree | Agree | Strongly agree |
| --- | --- | --- | --- | --- | --- | --- | --- |
| With my current tools, I can view an individual patient's CGM data and relevant EHR data together in one place. | 4 | 4 | 0 | 0 | 0 | 0 | 0 |
| With my current tools, I can review my patient panel without opening each patient's record individually. | 5 | 3 | 0 | 0 | 0 | 0 | 0 |
| With my current tools, I can sort or filter my panel to identify patients who may need attention. | 4 | 4 | 0 | 0 | 0 | 0 | 0 |
| With my current tools, I can adapt how clinical information is displayed to fit the way I work. | 3 | 2 | 1 | 1 | 1 | 0 | 0 |
| I have enough time in my usual workflow to review my patient panel as often as I think I should. | 2 | 3 | 2 | 1 | 0 | 0 | 0 |
| When reviewing my patient panel, I am confident I am not missing patients who may need attention. | 2 | 4 | 1 | 1 | 0 | 0 | 0 |

| Coding Background | | n |
| --- | --- | --- |
| **Rate your general programming experience** | None | 4 |
| | Beginner | 2 |
| | Intermediate | 1 |
| | Advanced | 1 |
| **How often do you use generative AI tools, for any purpose?** | Never | 1 |
| | I have tried them once or twice | 1 |
| | Less than monthly | 1 |
| | Monthly | 1 |
| | Weekly | 2 |
| | Daily or almost daily | 2 |
| **Before today, how often had you used a coding agent?** | Never | 5 |
| | Once or twice | 2 |
| | Occasionally | 1 |
| | Regularly | 0 |
| **Before today, how often had you created or substantially customized a report, dashboard, or data visualization for clinical work?** | Never | 6 |
| | Once or twice | 0 |
| | Occasionally | 2 |
| | Regularly | 0 |

#### Supplementary Table S2: Pre-session survey responses

| Participant | Claude Code Version | Model | Effort | Prompts | Questions answered | Total Session Time |
| --- | --- | --- | --- | --- | --- | --- |
| P260 | 2.1.295 | claude-opus-5-5 | medium | 5 | 7 | 16:34 |
| P374 | 2.1.289 | claude-opus-5-5 | medium | 9 | 6 | 30:00 |
| P421 | 2.1.299 | claude-opus-5-5 | medium | 7 | 2 | 27:13 |
| P453 | 2.1.293 | claude-opus-5-5 | medium | 3 | 10 | 30:01 |
| P555 | 2.1.293 | claude-opus-5-5 | medium | 7 | 6 | 30:03 |
| P569 | 2.1.299 | claude-opus-5-5 | medium | 8 | 6 | 29:38 |
| P766 | 2.1.299 | claude-opus-5-5 | medium | 10 | 2 | 29:51 |
| P920 | 2.1.309 | claude-opus-5-5 | medium | 8 | 0 | 21:33 |

##### Supplementary Table S3: Claude Code data from each session

“Questions answered” refers to questions Claude posed where the user selected an answer from a set of options. Total session time was computed using session recordings.

| Session Recap | | n |
| --- | --- | --- |
| **How well did the final view address the clinical task you chose?** | Not at all | 0 |
| | A little | 0 |
| | Partly | 2 |
| | Mostly | 2 |
| | Completely | 4 |
| **Why did your building session end? (Select the single best answer)** | I reached the result I wanted | 4 |
| | I decided the result was good enough, although I could have made additional changes | 1 |
| | Time ended before the result was good enough | 2 |
| | Errors or technical problems prevented further progress | 0 |
| | I did not know how to continue or became frustrated | 0 |
| | I stopped for another reason | 1 |
| **Which best describes the help you received from the technical assistant during the building period?** | None | 0 |
| | Brief orientation or clarification only | 5 |
| | Occasional help phrasing a request or resolving a problem | 3 |
| | Help was needed at several points | 0 |
| | Substantial step-by-step assistance | 0 |

| Errors | | n |
| --- | --- | --- |
| **During the session, which of the following occurred? (Select all that apply) If “None of these occurred” is selected, do not select another response.** | The coding agent misunderstood what I asked it to do. | 0 |
| | A request caused an error or made the application stop working. | 0 |
| | A requested change altered something else unexpectedly. | 0 |
| | The view used a patient, time period, data element, or definition other than the one I intended. | 0 |
| | A calculation or displayed value appeared incorrect. | 0 |
| | A display was confusing or potentially misleading. | 0 |
| | I could not determine whether part of the output was correct. | 0 |
| | None of these occurred. | 7 |
| | Other: The synthetic data did not have data points for the scenarios I wanted to model so I had to create synthetic results before refining the view. | 1 |

#### Supplementary Table S4: Post-session survey responses

| **Category** | **Correctness** | | **Security** | | **Performance Efficiency** | | **Maintainability** | |
|---|---|---|---|---|---|---|---|---|
| **Criteria** | **Data handling** | **Data processing** | **Environment variables** | **Dependency injection /dependency review** | **General code standards** | **TypeScript standards** | **Code Cleanliness** | **Code Coverage** |
| **Template** | | | PASS | PASS | 42.05 | PASS | PASS | |
| P555 | 3 | EDGE CASES<br>Poor datetime handling and parallel implementations of core logic. | PASS | PASS | 42.10 ↑ | PASS | PASS | INCREASED ↑ |
| P374 | 3 | CORRECT | PASS | PASS | 41.17 ↓ | PASS | PASS | INCREASED ↑ |
| P453 | 3 | EDGE CASES<br>Poor datetime handling. Did not report errors to the user. | PASS | PASS | 43.92 ↑ | PASS | PASS | INCREASED ↑ |
| P260 | 3 | EDGE CASES<br>Poor datetime handling. | PASS | PASS | 41.26 ↓ | PASS | PASS | INCREASED ↑ |
| P569 | 3 | CORRECT | PASS | PASS | 42.22 ↑ | PASS | PASS | INCREASED ↑ |
| P421 | 2<br>Function created to export data related to scheduled task | CORRECT | PASS | PASS | 41.98 ↓ | PASS | PASS | INCREASED ↑ |
| P920 | 3 | CORRECT | PASS | PASS | 42.46 ↑ | PASS | PASS | DECREASED ↓ |
| P766 | 3 | CORRECT | PASS | PASS | 41.69 ↓ | PASS | PASS | INCREASED ↑ |

#### Supplementary Table S5: Software evaluation for code generated across all sessions

### Supplementary Figures

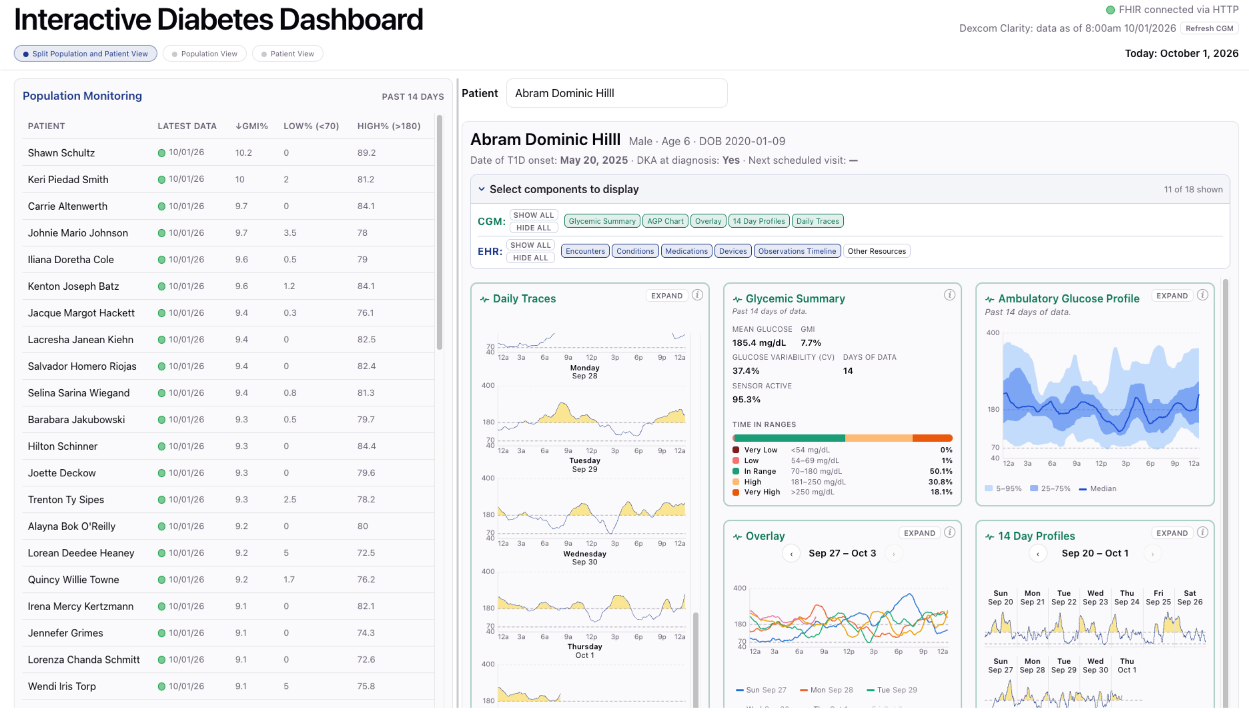



| PATIENT | LATEST DATA | ↓GMI% | LOW% (<70) | HIGH% (>180) |
| --- | --- | --- | --- | --- |
| Shawn Schultz | 10/01/26 | 10.2 | 0 | 89.2 |
| Keri Piedad Smith | 10/01/26 | 10 | 2 | 81.2 |
| Carrie Altenwerth | 10/01/26 | 9.7 | 0 | 84.1 |
| Johnie Mario Johnson | 10/01/26 | 9.7 | 3.5 | 78 |
| Iliana Doretha Cole | 10/01/26 | 9.6 | 0.5 | 79 |
| Kenton Joseph Batz | 10/01/26 | 9.6 | 1.2 | 84.1 |
| Jacque Margot Hackett | 10/01/26 | 9.4 | 0.3 | 76.1 |
| Lacresha Janean Kiehn | 10/01/26 | 9.4 | 0 | 82.5 |
| Salvador Homero Riojas | 10/01/26 | 9.4 | 0 | 82.4 |
| Selina Sarina Wiegand | 10/01/26 | 9.4 | 0.8 | 81.3 |
| Barabara Jakubowski | 10/01/26 | 9.3 | 0.5 | 79.7 |
| Hilton Schinner | 10/01/26 | 9.3 | 0 | 84.4 |
| Joette Deckow | 10/01/26 | 9.3 | 0 | 79.6 |
| Trenton Ty Sipes | 10/01/26 | 9.3 | 2.5 | 78.2 |
| Alayna Bok O'Reilly | 10/01/26 | 9.2 | 0 | 80 |
| Lorean Deedee Heaney | 10/01/26 | 9.2 | 5 | 72.5 |
| Quincy Willie Towne | 10/01/26 | 9.2 | 1.7 | 76.2 |
| Irena Mercy Kertzmann | 10/01/26 | 9.1 | 0 | 82.1 |
| Jennefer Grimes | 10/01/26 | 9.1 | 0 | 74.3 |
| Lorenza Chanda Schmitt | 10/01/26 | 9.1 | 0 | 72.6 |
| Wendi Iris Torp | 10/01/26 | 9.1 | 5 | 75.8 |



**Supplementary Figure S1: Template app layout hosting synthetic patient data**

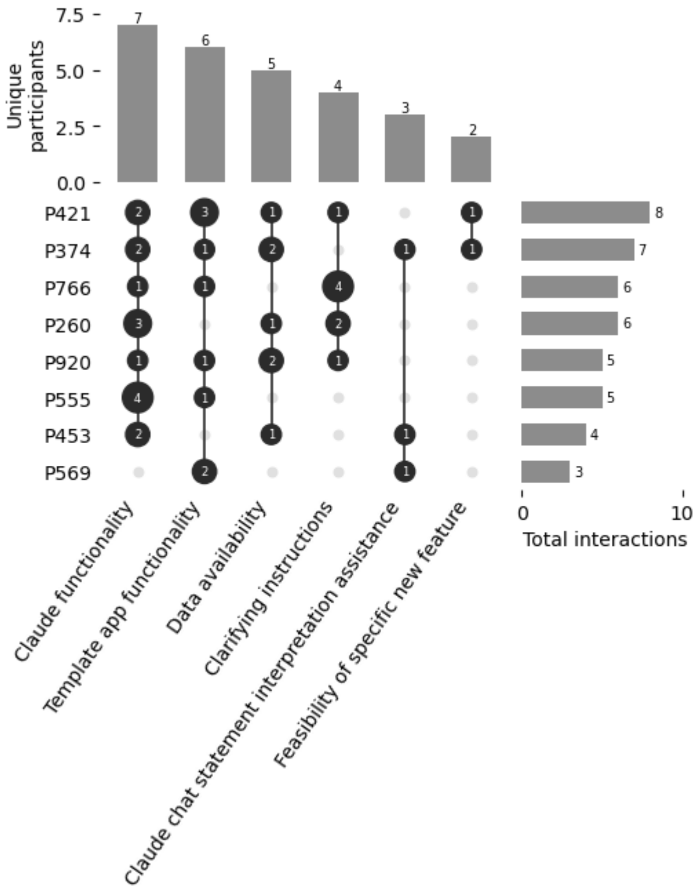


**Supplementary Figure S2. Interactions between the study team and the participant during the session**

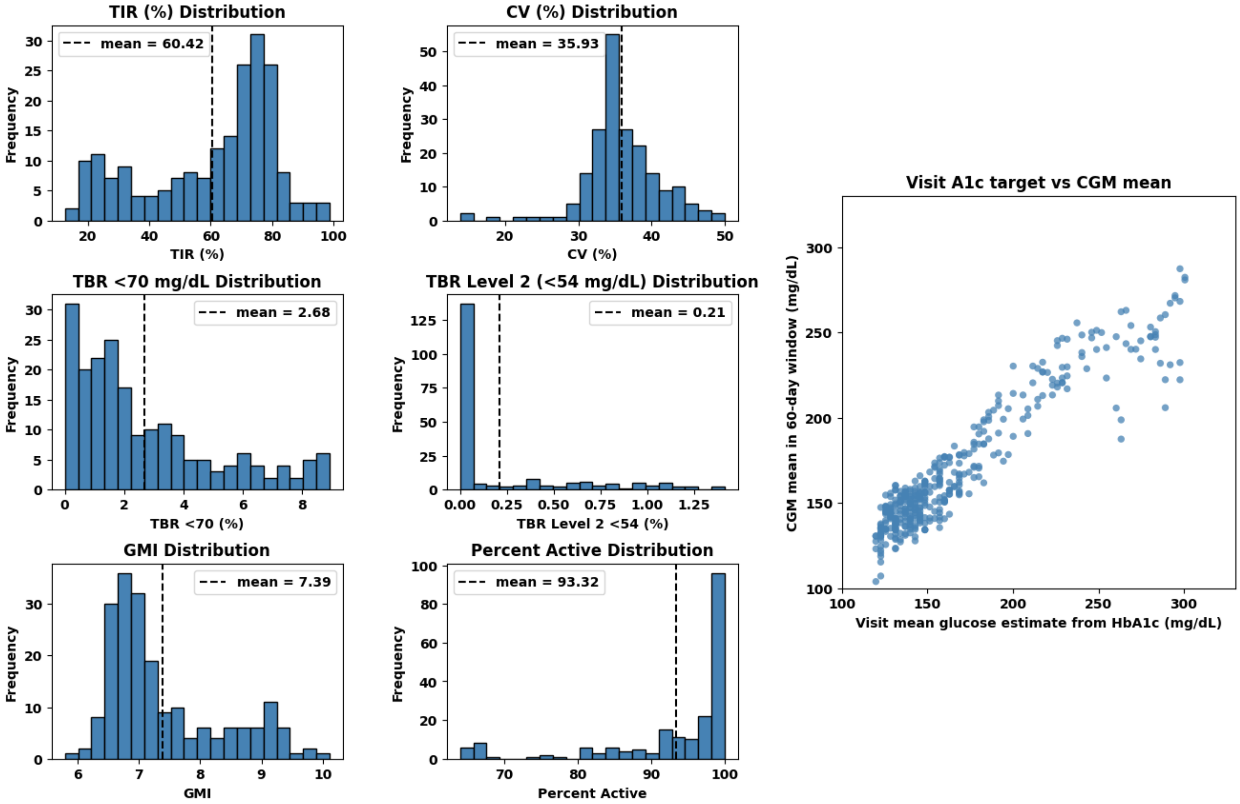


**Supplementary Figure S3: Distribution of CGM characteristics in cohort**

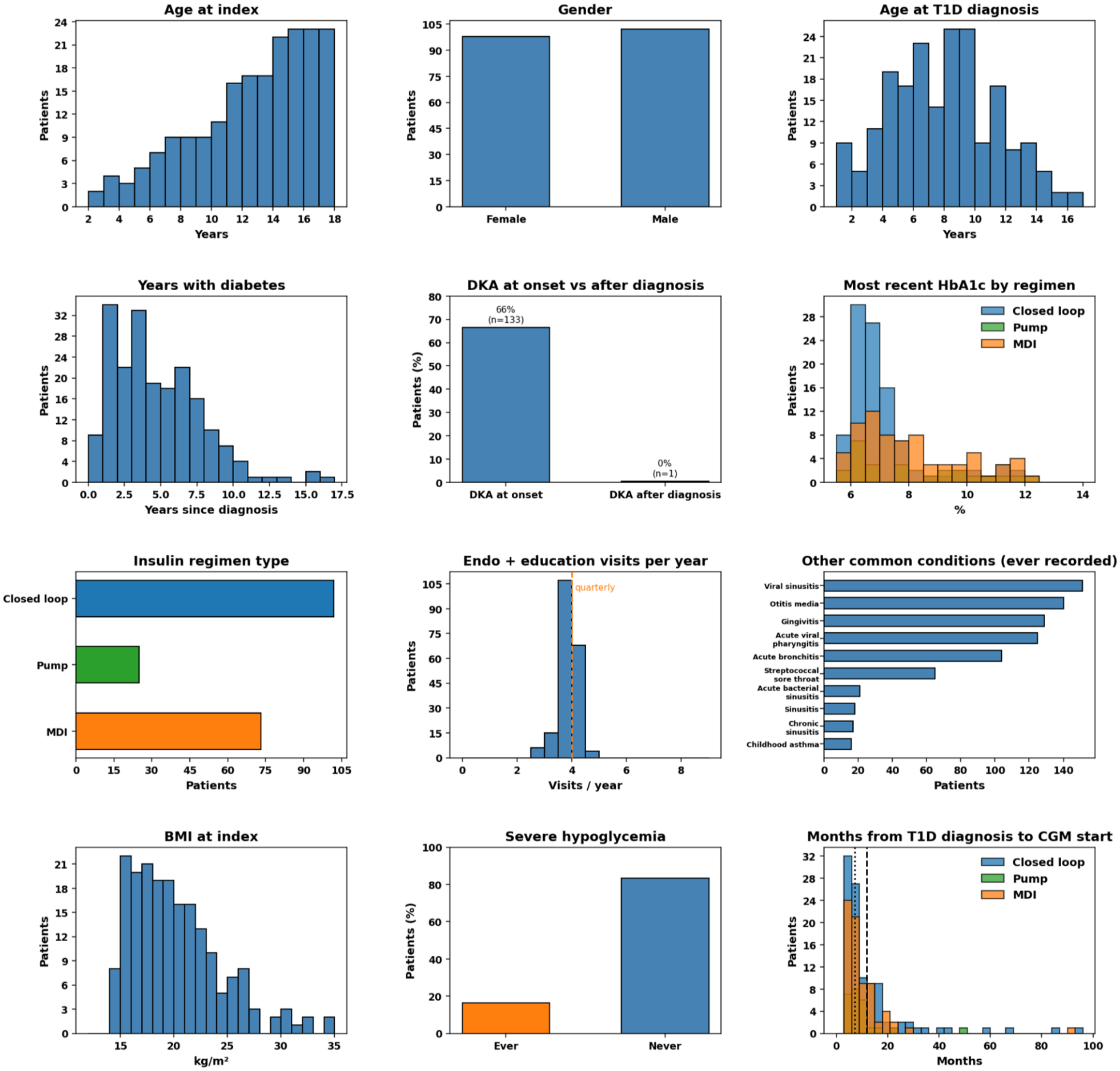


**Supplementary Figure S4: Distribution of EHR characteristics in cohort**

11. OSV-Scanner. 2026.

12. Fast TypeScript Analyzer (FTA). 2026.

13. TypeScript (tsc). 2026.

14. oxlint. 2026.

15. Prettier. 2026.

16. vitest. 2026.
